# Loneliness and White Matter Hyperintensity Burden in Older Adults: An Ancillary Study of the ACE Trial

**DOI:** 10.64898/2026.12.03.26369605

**Authors:** Yueyang Chi, Akiko Mizuno, Jiatong Li, Mengyi Li, Yuanzhe Huang, Max Rose, Ian Jacobs, Sejuty Minhaj, Beth Snitz, Yuefang Chang, Xiaoming Hu, Mindy Coccari, Akira Sekikawa, Shaolin Yang, Howard Aizenstein, Minjie Wu

**Author notes:** Correspondence concerning this article should be addressed to Minjie Wu, University of Pittsburgh, School of Medicine Department of Psychiatry. Address: GPN Lab, 3501 Forbes Ave, Suite 735, Pittsburgh PA 15213.

## Abstract

Loneliness is a potentially modifiable psychosocial risk factor for brain aging in late life. White matter hyperintensities (WMH) reflect cerebral small vessel disease (SVD), whereas carotid-femoral pulse wave velocity (cfPWV) reflects aortic stiffness. In this study, we investigated whether loneliness is associated with SVD, aortic stiffness, or both in older adults without dementia. We studied 110 participants (mean age 71.1 ± 4.7 years, 52% male) from the Sex, Equol, and Risk of Alzheimer’s study. Loneliness was assessed with the UCLA Loneliness Scale Version 3. WMH volume was quantified from T2-weighted FLAIR images using a transformer-based U-Net model, normalized to intracranial volume, and natural log-transformed; cfPWV was measured with the SphygmoCor XCEL system. Multivariable linear regression related loneliness to each outcome, adjusting for age, sex, race, BMI, education, hyperlipidemia, hypertension, diabetes, and APOE ε4 status. Higher loneliness was associated with greater WMH volume (β = 0.027, 95% CI [0.004, 0.050], *P* = 0.021), and this persisted under full adjustment (β = 0.029, 95% CI [0.006, 0.051], *P* = 0.012). Loneliness was not associated with cfPWV (adjusted β = −0.028, 95% CI [−0.060, 0.005], *P* = 0.093). Sex-stratified analyses showed a significant association in males (β = 0.052, *P* < 0.001) but not females (β = 0.002, *P* = 0.939). The sex-by-loneliness interaction was not significant (*P* = 0.170). Loneliness was associated with WMH, identifying loneliness as a potential modifiable risk factor for cerebral small vessel disease. Longitudinal and interventional studies are warranted to determine whether reducing loneliness mitigates WMH progression.

## Introduction

Loneliness, distinct from objective social isolation, is a prevalent and modifiable psychosocial determinant of health in older adults, affecting an estimated 27.6% globally and 30.5% in North America [1]. It is associated with increased early mortality [2] and with cognitive impairment, depressive symptoms, and physical-function limitations in late life [3,4]. Furthermore, cumulative loneliness is associated with faster memory decline in community-dwelling older adults over the age of 50 living in the United States [5]. Loneliness is also multidimensional, encompassing an individual sense of isolation and connection through intimate relationships and larger groups [6]. Despite these associations, the neurobiological correlates of late-life loneliness, and whether they differ across its dimensions, remain underspecified.

Physiologically, loneliness has been linked to elevated blood pressure and chronic inflammatory signaling [7,8], suggesting that it may contribute to structural brain changes beyond psychological distress in late life. In older adults, loneliness has been associated with elevated systemic inflammation, with meta-analytic evidence indicating an association with serum interleukin-6 (IL-6) levels [9], longitudinal data showing that loneliness predicts increases in C-reactive protein (CRP) and fibrinogen in males [10], and cross-sectional findings associating trait loneliness with elevated CRP in community-dwelling older adults [11]. Together, these findings position systemic inflammation as a plausible pathway through which loneliness could preferentially affect the cerebral microvasculature.

White matter hyperintensities (WMH) are an established marker of cerebral small vessel disease (SVD) [12] and predict faster cognitive decline, a roughly tripled risk of stroke, and a doubled risk of dementia in the general population [13]. Supporting a role for inflammation in WMH, IL-6 has been shown to partially mediate the association between visceral obesity and deep WMH in a population-based sample of adults [14]. Greater WMH burden has also been associated with depressive symptoms, consistent with a vascular model of late-life depression operating through inflammatory, hypoperfusion, and white matter disconnection pathways [15–17].

Beyond SVD, aortic stiffness has been associated with greater WMH burden in older adults [18]. Higher carotid-femoral pulse wave velocity (cfPWV), the reference-standard measure of aortic stiffness [19], has been linked to compromised white matter microstructural integrity in older adults [20,21], consistent with aortic stiffness exposing the cerebral microvasculature to greater pulsatile energy. Although SVD and aortic stiffness share risk factors, they arise through mechanistically distinct processes, making it unclear whether loneliness would relate to both equally. Evidence linking loneliness to aortic stiffness in older adults remains limited, with associations reported primarily for social isolation [22] and for loneliness in younger cohorts [23]. Examining both markers allows us to test whether loneliness is associated with SVD, aortic stiffness, or both.

Prior studies have linked loneliness to structural brain changes in older adults. In mice, loneliness-like states have been linked to heightened activity in dorsal raphe dopamine neurons, increasing social-seeking behavior [24]. In humans, loneliness was associated with lower total cerebral volume and greater WMH burden in adults without dementia in the Framingham Study [25]. In the Rotterdam Study, loneliness was associated with smaller white matter volume in male but not female participants, with no association observed for markers of SVD [26]. These studies varied in how white matter was measured and reached differing conclusions with respect to SVD. Whether loneliness is independently associated with WMH burden after accounting for vascular risk factors, and whether it is also related to aortic stiffness, remains unclear.

In this study of older adults without dementia, we investigated the association between loneliness and WMH burden. We hypothesized that higher scores on the UCLA Loneliness Scale Version 3 (UCLA-LS V3) [27] would be independently associated with greater WMH burden after adjusting for demographic and traditional vascular risk factors. As a secondary aim, we examined whether loneliness was associated with cfPWV. In exploratory analyses, we examined the associations between three UCLA-LS V3 subscales (Isolation, Relational Connectedness, and Collective Connectedness) [6] and WMH burden to identify which dimensions contribute to this association and conducted sex-stratified analysis. We additionally assessed the robustness of the loneliness-WMH association to partnership status and depressive symptoms and examined its relationship to global cognition.

## Materials and Methods

### Study Characteristics

Older participants (mean age 71.1 ± 4.7 years, range 65-85) without dementia enrolled in the Sex, Equol and Risk of Alzheimer’s Disease (SERA) study (R01AG085566), an ancillary study of the Arterial Stiffness, Cognition, and Equol (ACE) trial (NCT05741060), a Phase II multicenter randomized controlled trial testing equol supplementation in vascular and cognitive aging [28]. SERA additionally required active ACE enrollment, continued MRI eligibility, and consent to the supplementary visits. All demographic and health variables analyzed here were collected at the ACE baseline assessment.

### Ethical Considerations

The parent ACE trial and this ancillary study (SERA) were approved by the University of Pittsburgh Institutional Review Board (IRB). Written informed consent was obtained from all participants at the start of the parent ACE trial. For the current ancillary study (SERA), verbal informed consent was obtained by telephone, and a waiver of written consent was granted by the IRB. All study procedures were conducted in accordance with the ethical standards of the Declaration of Helsinki.

### MRI Data Acquisition

MRI data were acquired on a Siemens Prisma (Siemens Healthineers, Erlangen, Germany) 3T human MRI scanner at the Magnetic Resonance Research Center (MRRC) at the University of Pittsburgh at the ACE baseline visit. The imaging protocol included a T2-weighted fluid-attenuated inversion recovery (FLAIR) sequence for WMH quantification and a T1-weighted sequence for intracranial volume estimation. Axial 2D FLAIR images were obtained using the following sequence parameters: TR = 9690 ms, effective TE = 91 ms, TI = 2500 ms, slice thickness = 1.6 mm, flip angle = 150°, FOV = 256 × 256 × 140 mm^3^, number of slices = 87, voxel size = 0.8 × 0.8 × 1.6 mm3, and GRAPPA acceleration factor = 2. High-resolution T1-weighted images were acquired using an MP2RAGE sequence with the following parameters: TR = 5000 ms, TE = 2.98 ms, TI1/TI2 = 700/2500 ms, α1/α2 = 4°/5°, voxel size = 1 mm3 isotropic, and GRAPPA acceleration factor = 3. The MP2RAGE uniform (UNI) image was generated by combining the two inversion images to minimize B1+ inhomogeneities.

### MRI Data Analysis

WMH volume was quantified on the T2w FLAIR image using a transformer-based U-Net model (wmh_*seg)* developed in our lab [29]. The wmh_*seg* model uses an U-shaped architecture with transformer encoders and convolutional decoders to segment raw FLAIR images without preprocessing or parameter tuning. The model was trained on FLAIR scans acquired at 1.5T, 3T, and 7T across four sites and three manufacturers, with augmentation reproducing common MR artifacts (noise, inhomogeneity, and ghosting). On validation, wmh_*seg* produced WMH volumes that did not differ significantly from manual segmentation on 1.5T and 3T imaging. The resulting WMH volume was normalized by intracranial volume, which was estimated from the T1-weighted image using FreeSurfer (Version 7.4.1) [30]. Because the distribution of WMH fraction was right-skewed, values were then log-transformed (log-WMH) prior to statistical analysis. WMH volume was assessed at the ACE baseline MRI, prior to randomization and intervention, to ensure that the measurements reflected the participants’ underlying cerebrovascular health independent of any supplementation-related effects.

For each subject, the T2-FLAIR image was nonlinearly registered to a sex-specific FLAIR template (male and female Cognitively Intact Elderly (CIE) templates) and, separately, to a universal FLAIR template using symmetric diffeomorphic normalization (SyN) in ANTsPy [31,32]. The corresponding WMH segmentation mask was warped into template space with the resulting transforms using generic-label interpolation. Voxel-level WMH frequency maps were then computed as the proportion of subjects with a lesion at each voxel, separately for males (male template), females (female template), and all subjects combined (universal template).

### Carotid-Femoral Pulse Wave Velocity

Aortic stiffness was assessed at the ACE baseline by cfPWV using the SphygmoCor XCEL system (AtCor Medical, Sydney, New South Wales, Australia). CfPWV was calculated as the carotid-to-femoral path length divided by the pulse transit time between the carotid and femoral arterial waveforms [28]. The carotid to femoral path length was determined using the subtraction method [33]. Mean cfPWV was calculated as the average of two measurements per participant. Measurements were performed by trained and certified research technologists. The University of Pittsburgh Ultrasound Research Laboratory was the testing and quality control center. Reproducibility was excellent, with an intra-technologist intraclass correlation coefficient (ICC) of 0.985 and an inter-technologist ICC of 0.952.

### Measures

Loneliness was assessed using the 20-item UCLA Loneliness Scale Version 3 (UCLA-LS V3) [27] at the SERA baseline visit, approximately 12 months after the ACE baseline MRI [28]. Positively worded items were reverse scored, and item responses were summed to yield a total score (range 20–80). Three subscale scores were also calculated for Isolation (range 11–44), Relational Connectedness (range 5–20), and Collective Connectedness (range 4–16), based on the three-factor structure identified by Hawkley et al. (2005) [6], replicated in middle-aged and older adults, and confirmed for the 20-item UCLA-LS V3 by confirmatory factor analysis [34]. Items 1, 5, 6, 9, 10, 15, 16, 19, and 20 were reverse scored [6]. Higher scores indicated greater loneliness. Loneliness data were collected on paper and digitally recorded through REDCap [35].

For vascular health measures, hyperlipidemia, hypertension, and diabetes status were self-reported at the ACE baseline visit and coded as binary indicators (presence vs. absence) in all analyses. Apolipoprotein E (APOE) genotype was determined from plasma collected at the ACE baseline visit and processed at the National Centralized Repository for Alzheimer’s Disease and Related Disorders (NCRAD) [28] and coded as APOE ε4 carrier versus non-carrier. Body mass index (BMI, kg/m^2^) was calculated from height and weight obtained at the baseline assessment. Educational level was self-reported and coded as a three-level categorical variable reflecting some college or less, college graduate, and post college. Marital status was self-reported across five categories and coded as a binary partnership variable indicating whether participants were partnered (married) or unpartnered (single, divorced, separated, or widowed). These measures were collected from questionnaires administered at the ACE baseline visit.

Global cognition was assessed using the Mini-Mental State Examination (MMSE) score obtained at the baseline of the ACE trial, scored from 0-30 with higher scores indicating better cognition [36]. At the SERA baseline visit, depressive symptoms were assessed using two measurements, the self-reported Center for Epidemiological Studies Depression Scale (CES-D) and the clinician administered Montgomery Åsberg Depression Rating Scale (MADRS), with higher scores on each indicating greater symptom severity [37,38].

### Statistical Analysis

Baseline characteristics were calculated for all demographic, clinical, and neuroimaging variables and summarized as mean (SD) or n (%) (Table 1). Multivariable linear regression models were used to examine associations between loneliness and WMH volume, with log-WMH specified as the dependent variable. Model 1 was univariate. Model 2 adjusted for age, sex, and race. Model 3 further adjusted for BMI, education, and APOE ε4 carrier status. Model 4 further adjusted for vascular risk factors (hypertension, hyperlipidemia, and diabetes). To aid interpretation, the loneliness coefficient was expressed as percentage change in WMH volume per standard deviation, calculated by exponentiating the coefficient given the natural-log transformation of the normalized WMH, and as an age-equivalent by dividing the loneliness coefficient by the age coefficient from the same model. Sex-stratified analyses were conducted to examine whether the association between loneliness and log-WMH differed between males and females, and a formal sex-by-loneliness interaction term was tested in the fully adjusted model. The association between loneliness and cfPWV was also examined using the same model structure as WMH, with cfPWV as the dependent variable. All analyses were performed using R (version 4.4.0, R Core Team, 2024) [39], with *P* < 0.05 considered the threshold for statistical significance.

**Figure 1:**
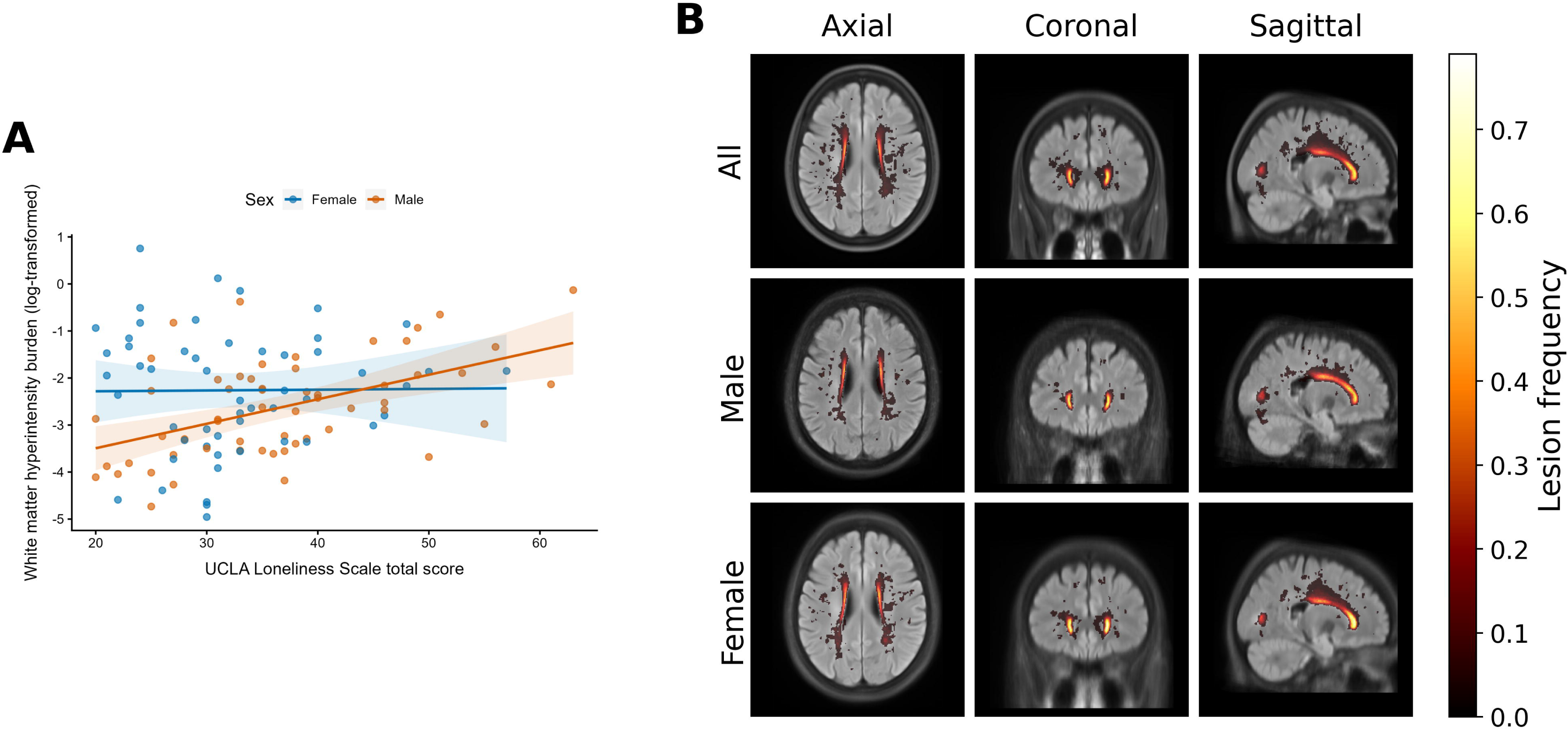
Sex-stratified association between loneliness and log-transformed white matter hyperintensity, and voxel-level lesion frequency. A. Scatter plot depicting the association of UCLA Loneliness Scale V3 total score and log-transformed WMH (log-WMH) in males (n = 57) and females (n = 53). Regression lines represent unadjusted linear associations within each sex. Shaded regions indicate 95% confidence intervals. The association was significant in males (β = 0.052, *P* < 0.001) but not females (β = 0.002, *P* = 0.939). The sex-by-loneliness interaction was not statistically significant (*P* = 0.170). B. Voxel-level WMH frequency maps overlaid on the FLAIR template, shown in axial, sagittal, and coronal views for male, female, and combined groups. Color indicates the fraction of subjects with a white matter hyperintensity at each voxel, from low (dark) to high (bright). Each slice is the location of maximum lesion frequency within its group.

**Table 1:** Baseline characteristics of all participants in the SERA ancillary sample (N= 110). For cfPWV, N=106. For MADRS, N=109.

| **Characteristic** | **N = 110**<sup>***1***</sup> |
|---|---|
| Age | 71.1 (4.7) |
| Sex (Female) | 53 (48%) |
| Race (non-Hispanic White) | 99 (90%) |
| BMI (kg/m<sup>2</sup>) | 27.2 (4.6) |
| APOE ε4 carrier | 26 (24%) |
| Education level |  |
| Some college or less | 25 (23%) |
| College graduate | 30 (27%) |
| Post college | 55 (50%) |
| Partnered | 77 (70%) |
| Diabetes | 7 (6.4%) |
| Hyperlipidemia | 29 (26%) |
| Hypertension | 40 (36%) |
| cfPWV (m/s) | 8.98 (1.65) |
| UCLA score total | 34.7 (9.6) |
| CES-D | 6.27 (6.51) |
| MADRS | 3.63 (4.32) |
| Log-WMH | -2.45 (1.19) |
| MMSE Score | 28.9 (1.2) |

<sup>***1***</sup> **Mean (SD); n (%)**

In exploratory analyses, we examined each of the three UCLA-LS V3 subscales (Isolation, Relational Connectedness, and Collective Connectedness) in relation to log-WMH and cfPWV using the fully adjusted model. In sensitivity analyses, we evaluated whether the loneliness-WMH association was robust to three potential confounders. For partnership status, we added partnership to the fully adjusted model and tested a loneliness-by-partnership interaction. For mood, we separately added depressive symptoms, assessed by the CES-D and MADRS, to the fully adjusted model, sex-stratified and for loneliness-by-sex interaction. For hypertension, we replaced self-reported hypertension with continuous measured systolic blood pressure in the fully adjusted model. In exploratory cognition analyses, we used linear regression to examine whether log-WMH (Model 5) or loneliness (Model 6) was associated with MMSE, each adjusted for age, sex, and race.

## Results

### Participant Characteristics

The analytic sample included 110 participants. Of these, 57 individuals (52%) were male, and the mean age was 71.1 years (±4.7). The sample was predominantly non-Hispanic White (90%). Full sample characteristics are presented in Table 1. Regarding self-reported vascular health, 29 (26%) had a history of hyperlipidemia, 40 (36%) hypertension, and 7 (6.4%) diabetes. Of the tested participants, 26 (24%) were identified as APOE ε4 carriers. The mean UCLA-LS V3 score was 34.7 (±9.6). Median WMH volume was 1.15 mL (IQR 0.49–2.95), while the mean log-WMH was −2.45 (±1.19). The mean cfPWV was 8.98 m/s (±1.65) and the baseline mean MMSE was 28.9 (±1.2). Four participants were unable to complete pulse wave velocity measurements and were excluded from cfPWV analyses (n = 106).

### Association between Loneliness and WMH Volume

In the fully adjusted model, higher loneliness was significantly associated with greater log-WMH (β = 0.029, 95% CI [0.006, 0.051], *P* = 0.012). This corresponds to approximately 32% greater WMH volume per standard deviation of loneliness, equivalent to the burden associated with roughly 2.6 additional years of age. The association remained significant when continuous systolic blood pressure replaced self-reported hypertension (β = 0.028, *P* = 0.015). Older age and female sex were each associated with greater log-WMH (Table 2). All three subscales (Isolation, Relational Connectedness, and Collective Connectedness) were associated with greater log-WMH in fully adjusted models, and results were consistent after Benjamini-Hochberg correction (all q < 0.05; Table 4).

**Table 2:** Linear regression models examining the associations between loneliness and log transformed WMH (log-WMH). Model 1: Unadjusted; Model 2: Model 1 + age, sex, race; Model 3: Model 2 + BMI, education level, and APOE ε4 carrier status; Model 4: Model 3 + hypertension, hyperlipidemia, and diabetes.

| **Characteristic** | **Model 1** |  |  | **Model 2** |  |  | **Model 3** |  |  | **Model 4** |  |  |
|  | **β** | **95% CI**<sup>*1*</sup> | ***P*** | **β** | **95% CI**<sup>*1*</sup> | ***P*** | **β** | **95% CI**<sup>*1*</sup> | ***P*** | **β** | **95% CI**<sup>*1*</sup> | ***P*** |
|---|---|---|---|---|---|---|---|---|---|---|---|---|
| UCLA loneliness score | 0.027 | 0.004, 0.050 | **0.021**\* | 0.027 | 0.005, 0.048 | **0.016**\* | 0.028 | 0.006, 0.050 | **0.013**\* | 0.029 | 0.006, 0.051 | **0.012**\* |
| Age at scan |  |  |  | 0.105 | 0.062, 0.148 | **<0.001**\* | 0.106 | 0.061, 0.150 | **<0.001**\* | 0.105 | 0.060, 0.150 | **<0.001**\* |
| Sex (ref= “Female”) |  |  |  | -0.528 | -0.941, -0.114 | **0.013**\* | -0.591 | -1.030, -0.148 | **0.009**\* | -0.628 | -1.084, -0.172 | **0.007**\* |
| Race (ref= “non-Hispanic White”) |  |  |  | -0.244 | -0.925, 0.437 | 0.479 | -0.279 | -0.984, 0.426 | 0.434 | -0.303 | -1.028, 0.422 | 0.409 |
| BMI (kg/m<sup>2</sup>) |  |  |  |  |  |  | 0.011 | -0.035, 0.056 | 0.643 | 0.000 | -0.049, 0.049 | 0.993 |
| Education level (ref= “some college or less”) |  |  |  |  |  |  |  |  |  |  |  |  |
| College graduate |  |  |  |  |  |  | 0.172 | -0.446, 0.790 | 0.582 | 0.193 | -0.440, 0.826 | 0.547 |
| Post college |  |  |  |  |  |  | 0.155 | -0.393, 0.702 | 0.576 | 0.157 | -0.396, 0.709 | 0.575 |
| APOE ε4 carrier |  |  |  |  |  |  | 0.319 | -0.163, 0.801 | 0.192 | 0.337 | -0.155, 0.829 | 0.177 |
| Hypertension |  |  |  |  |  |  |  |  |  | 0.226 | -0.239, 0.692 | 0.337 |
| Hyperlipidemia |  |  |  |  |  |  |  |  |  | -0.120 | -0.613, 0.372 | 0.629 |
| Diabetes |  |  |  |  |  |  |  |  |  | 0.194 | -0.695, 1.084 | 0.666 |

**<sup>*1*</sup> CI = Confidence Interval, \*denotes significance (*P* < 0.05)**

### Sex-Stratified Analyses

In adjusted models, females had greater log-WMH than males, equivalent to approximately 6.0 years of age, although the unadjusted sex difference was not significant (Table 2). Males reported significantly higher loneliness than females (36.8 ± 10.3 vs. 32.5 ± 8.3; t = −2.43, *P* = 0.017). When stratified by sex, the association between loneliness and log-WMH was significant in males (β = 0.052, 95% CI [0.028, 0.076], *P* < 0.001) but not in females (β = 0.002, 95% CI [−0.043, 0.046], *P* = 0.939), a pattern that persisted after adjustment for age. The sex-by-loneliness interaction term did not reach statistical significance (β = 0.032, 95% CI [−0.014, 0.079], *P* = 0.170). The same pattern was observed across all three subscales, each associated with log-WMH in males but not females, with no significant sex-by-subscale interaction (all P ≥ 0.112; Table 4).

### Association between Loneliness and Pulse Wave Velocity

We next examined the association between loneliness and cfPWV. Loneliness was not significantly associated with cfPWV in either unadjusted analysis (β = −0.011, 95% CI [−0.044, 0.023], *P* = 0.531) or full covariate adjustment (β = −0.028, 95% CI [−0.060, 0.005], *P* = 0.093). None of the three UCLA-LS V3 subscales were associated with cfPWV in fully adjusted models (*P* ≥ 0.069). Age was significantly associated with cfPWV in the adjusted model (Table 3).

**Table 3:** Linear regression models examining the association between loneliness (UCLA-LS) and carotid–femoral pulse wave velocity (cfPWV), adjusted for demographic, genetic, and vascular risk factors (n = 106). Four participants were unable to complete pulse wave velocity measurement at baseline. Loneliness was not significantly associated with cfPWV in all models.

| **Characteristic** | **Model 1** |  |  | **Model 2** |  |  | **Model 3** |  |  | **Model 4** |  |  |
|  | **β** | **95% CI**<sup>*1*</sup> | ***P*** | **β** | **95% CI**<sup>*1*</sup> | ***P*** | **β** | **95% CI**<sup>*1*</sup> | ***P*** | **β** | **95% CI**<sup>*1*</sup> | ***P*** |
|---|---|---|---|---|---|---|---|---|---|---|---|---|
| UCLA loneliness score | -0.011 | -0.044, 0.023 | 0.531 | -0.022 | -0.053, 0.010 | 0.182 | -0.027 | -0.059, 0.005 | 0.099 | -0.028 | -0.060, 0.005 | 0.093 |
| Age at scan |  |  |  | 0.123 | 0.059, 0.186 | **<0.001**\* | 0.137 | 0.074, 0.201 | **<0.001**\* | 0.142 | 0.077, 0.206 | **<0.001**\* |
| Sex (ref= “Female”) |  |  |  | 0.320 | -0.290, 0.931 | 0.300 | 0.127 | -0.512, 0.765 | 0.694 | 0.114 | -0.541, 0.769 | 0.730 |
| Race (ref= “non-Hispanic White”) |  |  |  | 0.862 | -0.132, 1.856 | 0.089 | 0.919 | -0.087, 1.925 | 0.073 | 1.019 | -0.013, 2.051 | 0.053 |
| BMI (kg/m<sup>2</sup>) |  |  |  |  |  |  | 0.061 | -0.006, 0.128 | 0.072 | 0.056 | -0.016, 0.127 | 0.127 |
| Education level (ref= “some college or less”) |  |  |  |  |  |  |  |  |  |  |  |  |
| College graduate |  |  |  |  |  |  | 0.722 | -0.176, 1.620 | 0.114 | 0.809 | -0.110, 1.728 | 0.084 |
| Post college |  |  |  |  |  |  | 0.697 | -0.095, 1.489 | 0.084 | 0.730 | -0.070, 1.530 | 0.073 |
| APOE ε4 carrier |  |  |  |  |  |  | -0.386 | -1.087, 0.315 | 0.277 | -0.387 | -1.102, 0.328 | 0.285 |
| Hypertension |  |  |  |  |  |  |  |  |  | -0.015 | -0.686, 0.655 | 0.964 |
| Hyperlipidemia |  |  |  |  |  |  |  |  |  | 0.159 | -0.558, 0.875 | 0.661 |
| Diabetes |  |  |  |  |  |  |  |  |  | 0.783 | -0.551, 2.117 | 0.247 |

<sup>***1***</sup> **CI = Confidence Interval,** \***denotes significance (*P* < 0.05)**

**Table 4:** Linear regression models examining associations between UCLA-LS V3 subscales and log-transformed WMH volume (n = 110). Full-sample models are shown unadjusted and fully adjusted (Model 4 covariates); sex-stratified models are shown unadjusted and adjusted for age. Reference category for sex is female.

| **Subscale** | **Unadjusted** |  |  | **Adjusted** |  |  |
|  | **β** | **95% CI**<sup>*1*</sup> | ***P*** | **β** | **95% CI**<sup>*1*</sup> | ***P*** |
|---|---|---|---|---|---|---|
| *Full Sample (n = 110)* |  |  |  |  |  |  |
| Isolation | 0.042 | 0.004, 0.080 | **0.031**\* | 0.043 | 0.007, 0.079 | **0.019**\* |
| Relational Connectedness | 0.079 | -0.010, 0.168 | 0.081 | 0.090 | 0.000, 0.179 | **0.049**\* |
| Collective Connectedness | 0.128 | 0.023, 0.232 | **0.017** \* | 0.138 | 0.031, 0.245 | **0.012**\* |
| *Males (n=57)* |  |  |  | **Adjusted for Age** |  |  |
| Isolation | 0.088 | 0.045, 0.130 | **<0.001**\* | 0.075 | 0.033, 0.116 | **<0.001**\* |
| Relational Connectedness | 0.156 | 0.065, 0.246 | **<0.001**\* | 0.123 | 0.033, 0.214 | **0.009**\* |
| Collective Connectedness | 0.219 | 0.113, 0.325 | **<0.001**\* | 0.181 | 0.074, 0.289 | **0.001**\* |
| *Females (n = 53)* |  |  |  |  |  |  |
| Isolation | 0.001 | -0.063, 0.065 | 0.980 | 0.011 | -0.046, 0.068 | 0.697 |
| Relational Connectedness | -0.017 | -0.217, 0.183 | 0.867 | 0.027 | -0.152, 0.205 | 0.764 |
| Collective Connectedness | 0.061 | -0.175, 0.297 | 0.607 | 0.043 | -0.167, 0.253 | 0.682 |
| *Sex × Subscale Interaction Terms (Fully Adjusted Model)* |  |  |  |  |  |  |
| Isolation × Sex (ref= “Female”) |  |  |  | 0.059 | -0.014, 0.132 | 0.112 |
| Relational Connectedness × Sex (ref= “Female”) |  |  |  | 0.087 | -0.114, 0.287 | 0.392 |
| Collective Connectedness × Sex (ref= “Female”) |  |  |  | 0.116 | -0.113, 0.345 | 0.318 |

<sup>***1***</sup> **CI = Confidence Interval, \*denotes significance (*P* < 0.05)**

### Exploratory Analysis

Loneliness did not differ by partnership status (partnered 34.4 vs. not partnered 35.3, *P* = 0.674). The association between loneliness and log-WMH remained significant after adjustment for partnership status (β = 0.028, 95% CI [0.005, 0.051], *P* = 0.016), which was not itself associated with log-WMH (β = 0.204, *P* = 0.419). The loneliness × partnership interaction was not significant (β = −0.005, 95% CI [−0.051, 0.042], *P* = 0.832). The unpartnered group was predominantly female (24 of 33, 73%; χ² *P* = 0.002).

After adjustment for depressive symptoms, the overall association between loneliness and log-WMH was attenuated for the CES-D (β = 0.025, 95% CI [-0.002, 0.051], P = 0.067) and MADRS (β = 0.023, 95% CI [-0.002, 0.048], P = 0.070), although depressive symptoms were not independently associated with log-WMH in these models (CES-D β = 0.011, P = 0.570; MADRS β = 0.024, P = 0.380). When stratified by sex, the association in males remained significant after adjustment for both CES-D (β = 0.042, P = 0.011) and MADRS (β = 0.039, P = 0.015), while the association in females remained nonsignificant (both P > 0.8). The loneliness-by-sex interaction remained non-significant for both CES-D (β = 0.034, P = 0.148) and the MADRS (β = 0.041, P = 0.088).

Neither log-WMH nor loneliness was significantly associated with MMSE performance after adjusting for age, sex, and race (Model 5: β = −0.107, 95% CI [−0.316, 0.101], *P* = 0.310; Model 6: β = −0.004, 95% CI [−0.028, 0.020], *P* = 0.763). Non-White participants had lower MMSE scores in both models (β = −0.801, *P* = 0.038; β = −0.774, *P* = 0.046) (Table 5).

**Table 5:**
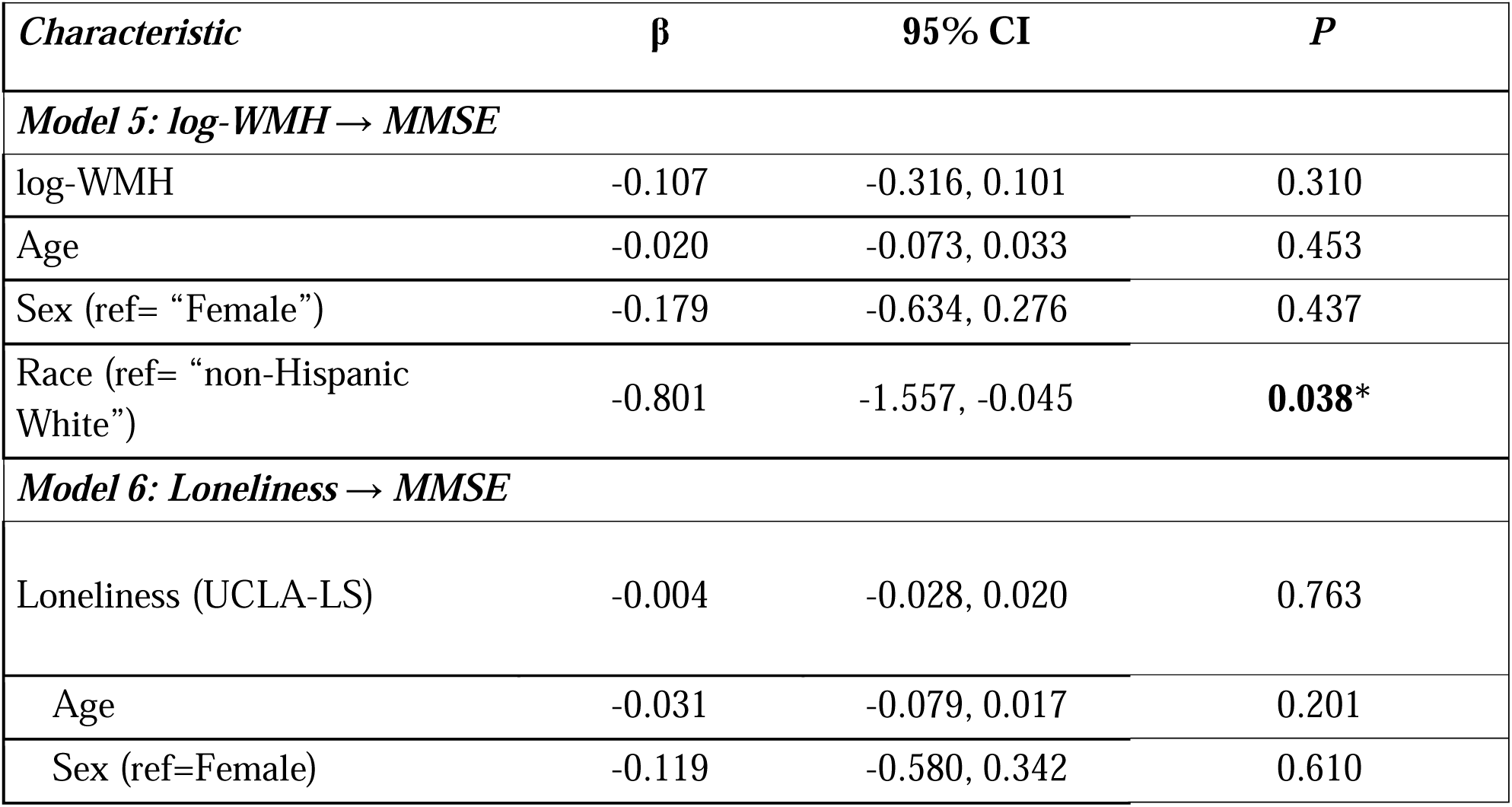
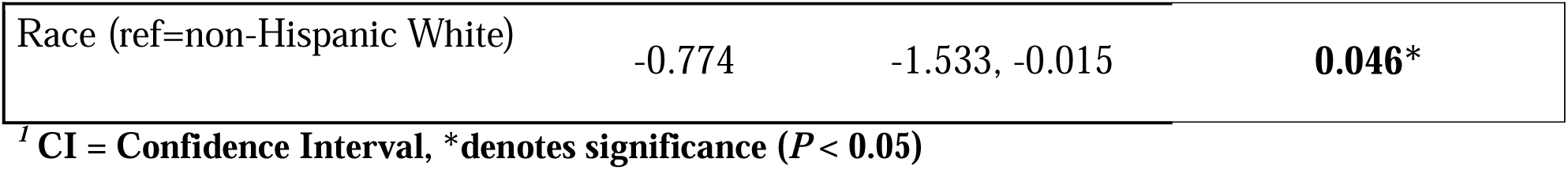
Linear regression models examining associations between log-WMH (Model 5) and loneliness (Model 6) with MMSE performance, adjusted for age, sex, and race (n = 110). Neither WMH volume nor loneliness was significantly associated with MMSE performance.

| ***Characteristic*** | **β** | **95% CI** | ***P*** |
|---|---|---|---|
| ***Model 5: log-WMH → MMSE*** |  |  |  |
| log-WMH | -0.107 | -0.316, 0.101 | 0.310 |
| Age | -0.020 | -0.073, 0.033 | 0.453 |
| Sex (ref= “Female”) | -0.179 | -0.634, 0.276 | 0.437 |
| Race (ref= “non-Hispanic White”) | -0.801 | -1.557, -0.045 | **0.038**\* |
| ***Model 6: Loneliness → MMSE*** |  |  |  |
| Loneliness (UCLA-LS) | -0.004 | -0.028, 0.020 | 0.763 |
| Age | -0.031 | -0.079, 0.017 | 0.201 |
| Sex (ref=Female) | -0.119 | -0.580, 0.342 | 0.610 |
| Race (ref=non-Hispanic White) | -0.774 | -1.533, -0.015 | **0.046**\* |

***<sup>1</sup>*** **CI = Confidence Interval, \*denotes significance (*P* < 0.05)**

## Discussion

In this cross-sectional study of community-dwelling older adults without dementia, higher loneliness was associated with greater WMH volume, independent of demographic characteristics, APOE ε4 carrier status, and vascular risk factors, but was not significantly associated with cfPWV. In exploratory sex-stratified analyses, the association was observed in males but not females, although the sex-by-loneliness interaction was not significant.

The present findings extend prior neuroimaging evidence from the Framingham Study [25] and the Rotterdam Study [26], which reported associations between loneliness and structural brain changes in older adults without dementia. Notably, the Framingham imaging analyses were reported in a subgroup without an APOE ε4 allele, whereas the present association persisted with carriers retained and ε4 status modeled as a covariate. While prior work has linked loneliness and social isolation to cardiovascular and brain measures separately, to our knowledge this is the first study to evaluate perceived loneliness against markers of both SVD and aortic stiffness simultaneously in older adults without dementia.

Prior studies examining loneliness and brain structure in older adults have reported mixed results. The ARIRANG study, a Korean cohort of 785 community-dwelling older adults, found loneliness associated with volumetric reductions in frontal white matter, putamen, and globus pallidus but not WMH [40], and the Rotterdam Study reported no association between social health markers and markers of SVD [26]. In contrast, the KSHAP study, another Korean cohort of 173 older adults without dementia, found that WMH volume mediated the association between loneliness and memory function [41]. Moreover, our findings add to the cohorts reporting a loneliness-WMH association, within a literature whose mixed results likely reflect several methodological and population differences. In the Framingham and Rotterdam analyses, loneliness was assessed with a single dichotomized Center for Epidemiologic Studies Depression Scale (CES-D) item, whereas the KSHAP, ARIRANG, and present studies used the multi-item UCLA scale. Differences in WMH quantification and normalization may be more consequential, alongside variation in neurological exclusion criteria [40]. Differences in social and economic conditions [42] and regional vascular risk factors [43] may also contribute.The association persisted after adjustment for demographic, genetic, and vascular risk factors. Relative to age, a leading non-modifiable correlate of WMH, and to systolic blood pressure, a leading modifiable one, the per-standard-deviation association was modest, but non-trivial [44]. The association between loneliness and WMH was attenuated after adjustment for depressive symptoms. Because loneliness and depression are closely related aspects of psychosocial distress, some attenuation is expected when both are modeled together. That the depressive symptoms were not associated with WMH suggests that this overlap, rather than a depressive effect, accounts for the attenuation. Depressive symptom burden in our cohort was low, with a mean CES-D of 6.27 well below the standard threshold of 16 for clinically significant symptoms [37] and a mean MADRS of 3.63 within normal range. The pooled association was further weakened by the lack of a significant association in females, whereas in males it remained significant after adjustment for both the CES-D and MADRS. The direction of the association is consistent with prior work linking psychosocial exposures such as depression and chronic stress to WMH burden [15,16], although differences in exposures, measures, and WMH quantification preclude direct comparison of effect sizes.

Additionally, multiple pathophysiological pathways may link loneliness with WMH. Loneliness in prior literature has been shown to act as a chronic stressor with a wide range of physiological effects, several of which are relevant to cerebrovascular health [7,8,45], and stressful life events have been shown to predict WMH progression [46]. Because WMH is a marker of SVD, these stress-related processes could each contribute to the small-vessel damage it reflects. Although social isolation has been mapped to heightened dorsal raphe dopamine activity in mice, the specific pathways connecting loneliness to SVD remain unknown [24]. Identifying which of these pathways are involved is an important direction for future studies.

We also evaluated whether loneliness was associated with carotid–femoral pulse wave velocity (cfPWV). The association was not significant in the fully adjusted model. Age was significantly associated with cfPWV, consistent with its established role as a determinant of aortic stiffness [19,33]. In contrast to the observed association between loneliness and WMH, loneliness was not significantly associated with cfPWV. Although SVD and aortic stiffness represent distinct vascular phenotypes, their underlying mechanisms may overlap. SVD involves pathological changes in the cerebral small vessels associated with processes including endothelial dysfunction and impaired cerebral perfusion [12], whereas aortic stiffness primarily reflects structural and functional changes in the walls of large elastic arteries [19].

This pattern complements work by Maruhashi et al., who found that objective social isolation, measured by the Lubben Social Network Scale, was associated with greater aortic stiffness in older adults [22]. Their analysis used brachial-ankle pulse wave velocity in a larger sample (N = 357), whereas the present study assessed cfPWV, the reference-standard non-invasive measure of aortic stiffness, in a smaller cohort. These methodological differences, together with the distinction between objective isolation and perceived loneliness, may contribute to the divergent findings. It is possible that loneliness and social isolation, the subjective and objective dimensions of social experience, may have different impacts on cerebrovascular health, with objective isolation associated with aortic stiffness and perceived loneliness with SVD. Future studies will be needed to directly compare loneliness and isolation against small and large-vessel measures within one cohort.

The loneliness-WMH association was not confined to any single dimension of loneliness. Although the three UCLA-LS V3 subscales capture distinct dimensions of connection, each associated with a different aspect of social network structure in older adults [6], all related to WMH burden to a similar degree. This consistency suggests that the association is not confined to feelings of isolation but extends to the perceived quality of close relationships and a sense of collective belonging. On the other hand, none of the three subscales was associated with cfPWV in fully adjusted models. No loneliness subscale extended to aortic stiffness, reinforcing the divergence from objective isolation noted above by Maruhashi et al [22].

The greater WMH burden observed in females was not accompanied by any association with loneliness, suggesting that whatever drives this excess is distinct from loneliness. One likely contributor is the higher, menopause-linked WMH burden reported in older females [47]. This burden may reflect reduced estrogen protection of the cerebral vasculature after menopause, consistent with reports that higher estrone, the main postmenopausal estrogen, tracks lower WMH burden in females [48]. The association in males, by contrast, echoes the KSHAP study, which found the loneliness–WMH–memory pathway significant only in males [41], and the Rotterdam Study, which reported smaller white matter volumes among lonely male but not female participants, with a significant sex interaction [26]. As reviewed by Park et al., older males may rely more heavily on single intimate relationships for social support, which may render them more susceptible to the consequences of loneliness when those connections diminish [41]. Partnership did not account for this pattern, as it tracked sex rather than contributing independently. These observations are consistent with a stronger loneliness–WMH association in males, although the non-significant interaction means a sex difference cannot be established from these data.

Global cognition, assessed by the MMSE, was not associated with WMH or loneliness, but the restricted range of the MMSE scores in this cognitively normal sample limits its sensitivity to subtle cognitive differences, and this null result should be interpreted with caution.

This study has several limitations. Because loneliness was assessed approximately 12 months after the MRI, the WMH measurement preceded the loneliness assessment. Therefore, we treat the association as cross-sectional and cannot establish causal direction, so longitudinal data are needed to clarify whether loneliness contributes to WMH accumulation or whether their co-occurrence reflects shared underlying risk factors. The sample was also modest in size (N = 110) and drawn from a single site, and its predominantly non-Hispanic White, highly educated, partnered, and cognitively normal composition constrains both statistical power and generalizability to more diverse populations. In addition, the sex-stratified and subscale analyses were exploratory, and the non-significant interaction terms may reflect limited power to detect moderation rather than a true absence of effect. Finally, although the loneliness-WMH association persisted after adjustment for major vascular risk factors (hypertension, hyperlipidemia, diabetes, and APOE ε4 status), the inflammatory markers hypothesized to mediate it, notably IL-6 and CRP, were not available in the present analysis.

In this cohort of older adults without dementia, greater loneliness was associated with greater WMH burden, independent of demographic and vascular risk factors. Unlike fixed determinants like age that influence WMH, loneliness is modifiable, and a growing set of individual and community-level interventions can reduce it. Loneliness could represent a modifiable factor relevant to cerebrovascular health in aging, complementing the pharmacological control of blood pressure and metabolic risk that currently anchors SVD prevention. Longitudinal and interventional studies are needed to test whether reducing loneliness alters WMH progression.

## Data Availability

Data will be made available upon reasonable request to corresponding authors.

## Acknowledgements

Research reported in this publication was supported by the National Institute On Aging (NIA) of the National Institutes of Health (NIH) under Award Numbers R01AG085566, R01AG074971, R01AG025516, and R01AG067018. The content is solely the responsibility of the authors and does not necessarily represent the official views of the National Institutes of Health. Samples from the National Centralized Repository for Alzheimer’s Disease and Related Dementias (NCRAD), which receives government support under a cooperative agreement grant (U24 AG021886) awarded by the National Institute on Aging (NIA), were used in this study. We thank contributors who collected samples used in this study, as well as patients and their families, whose help and participation made this work possible. Pharmavite LLC of Northridge, California, donated the study supplement agent and matching placebos. This project described was also supported by the NIH through Grant Numbers UL1TR001857, U24AG21886, P30AG024827, P30AG072947, DK56350, and T32 HL083825.

Review and approval for this study and all procedures was obtained from the University of Pittsburgh Institutional Review Board (STUDY22010165 and STUDY24050121). The University of Pittsburgh serves as the IRB of Record for this study. The study supplement has received Investigational New Drug Approval from the US Food and Drug Administration (IND#160142).

We thank the ACE participants, staff, and investigators. The authors would like to acknowledge the following trial personnel involved with recruitment, ongoing data collection and data management: Haley Dubovecky, Nicolas Perico Garcia, Nathaniel Steckel, Jeffrey Krystek, Andrew Poon, Rudra Shah, and Sommer Vansant (University of Pittsburgh School of Medicine); Deborah Cusick, Becky Meehan, Amy Flaugh, Julie Schivins, Annamaria Fort and Annamarie McDowell (University of Pittsburgh School of Public Health); Heather Crump, Sarah Moyer, Logan Hamm, Jillian Ingle and Mariah Hill (Wake Forest University School of Medicine); and Ashley Yeung, Maxim Mukherjee and Niveen Kaddoura (Emory University School of Nursing). We would also like to thank the University of Pittsburgh Investigational Drug Service and the IND & IDE support team.

Samples from the National Centralized Repository for Alzheimer’s Disease and Related Dementias (NCRAD), which receives government support under a cooperative agreement grant (U24 AG021886) awarded by the National Institute on Aging (NIA), were used in this study. We thank the contributors who collected the samples used in this study, as well as the patients and their families, whose help and participation made this work possible.

## Author Note

Data collection and preliminary analysis were sponsored by the National Institutes of Health.

